# Phenotype risk scores (PheRS) for eating disorder aid in the identification of novel eating disorder associated genetic loci

**DOI:** 10.64898/2026.11.30.26369334

**Authors:** Alexandra Scalici, Keira J. A. Johnston, Jiayi Xu, Tyne Miller Fleming, James T. Baker, Megan M. Shuey, Cynthia M. Bulik, Nancy J. Cox, Laura M. Huckins

## Abstract

**Background:** Eating disorders (EDs) such as anorexia nervosa (AN), bulimia nervosa (BN), and binge-eating disorder (BED) are complex neuropsychiatric traits. Genome-wide association studies (GWAS) of EDs have characterized their shared genetic architecture with neuropsychiatric and metabolic traits. However, ED GWAS sample sizes remain small due to underdiagnosis or under-disclosure in clinical settings. One way to increase power of ED genetic analyses is by identifying “likely” ED cases in EHR-linked biobanks and by integrating ED-associated phenome in genetic analyses.

**Methods:** We established phenome profiles for AN, BN, and BED in a large, deidentified electronic health record (EHR) system by phenome-wide association studies (PheWAS) of AN, BN, and BED. Using the effect estimates from each ED PheWAS, we constructed AN, BN, and BED phenotype risk scores (PheRS) in an BioVU and All of Us. We tested the predictive performance of each ED PheRS and conducted transcriptome-wide association studies (TWAS).

**Results:** We found that AN, BN, and BED are associated with neuropsychiatric and metabolic phenotypes and explored shared and differential phenotypic patters across EDs. Each PheRS is highly predictive of ED case control status, and is specific to each ED. Using PheRS in genetic association analyses identifies biologically relevant novel ED genes.

**Conclusions:** PheRS for EDs are an impactful tool to better phenotype EDs within EHRs to conduct better powered genomic analyses and promote novel gene discovery.

## Introduction

Eating disorders (EDs) such as anorexia nervosa (AN), bulimia nervosa (BN), and binge-eating disorder (BED) are complex neuropsychiatric disorders with high morbidity and mortality with AN having the highest mortality rate among neuropsychiatric disorders.^1,2^ Despite an age of onset during adolescence and poor prognoses, the identification of clinical biomarkers and novel targeted therapies for EDs remains limited.^3–6^ Large-scale genetic association studies have been instrumental in elucidating our understanding of the biological mechanisms underlying eating disorders (EDs). EDs are highly heritable, with heritability estimates ranging from ∼50-60% for AN and BN, and ∼40-57% for BED.^7–10^ As sequencing technologies have become more advanced and cost effective, the sample sizes of genome-wide association studies (GWAS) of complex traits have grown exponentially, promoting the discovery of novel genetic loci and expanding our understanding of underlying disease mechanisms. However, sample sizes for ED GWAS remain small in comparison to other complex neuropsychiatric traits.

Despite smaller sample sizes, GWAS of AN and BED have greatly expanded our understanding genetic mechanisms driving the complex clinical phenome associated with EDs. These large-scale genome-wide analyses have identified novel ED genes and have characterized shared genetic architecture between EDs and other neuropsychiatric traits as well as with metabolic and anthropometric traits.^11–13^ Clinically, EDs often co-occur with neuropsychiatric disorders such as anxiety, depression, and obsessive compulsive disorder.^14–16^ Despite these shared clinical features and the potential for diagnostic crossover may occur between different ED subtypes over time, AN, BN, and BED have distinct diagnostic criteria outlined in the Diagnostic and Statistical Manual of Mental Disorders – 5^th^ edition (DSM-5).^17–20^ Despite these diagnostic criteria, the variability in clinical phenome associated with EDs can lead to underdiagnosis and under-disclosure in clinical settings, reinforcing barriers to healthcare and challenges in participant recruitment for large genetic studies of EDs.

Electronic health records (EHRs) and EHR-linked biobanks such as BioVU and All of Us provide vast amounts of longitudinal phenotypic and genetic that can be used to better phenotype EDs and conduct better powered genetic studies. The use of phenome-wide association studies (PheWAS) to examine patterns of clinical phenome associated with both individual genetic variants and other clinical diagnoses within the EHR.^21,22^ Phenotype risk scores (PheRS) were first implemented to identify individuals within the EHR with undiagnosed Mendelian disorders, but have been deployed in a phenome-wide manner for multiple complex traits. This wide range of application of PheRS to pancreatic cancer screening, to contextualizing mechanisms of shared genetic architecture of eye diseases, and improved phenotyping of neuropsychiatric traits such as tic disorders and major depressive disorder.^23–30^ Improved and novel ways to characterize, compare, and integrate ED associated phenome into genetic analyses will aid in a greater understanding of the shared and distinct mechanisms associated with EDs.

Increased sample sizes and better powered genetic association studies of EDs are required to better understand the mechanisms that differentiate AN, BN, and BED, advance biomarker research, and identify targeted therapeutic interventions. In our study, we leverage large-scale EHR phenotype data to establish phenome profiles for AN, BN, and BED through the use of PheWAS and examine shared and distinct phenotypic correlates within the Vanderbilt University Medical Center Health System (VUMC).^21,31^ Using the significantly associated phenome for each ED, we constructed AN, BN, and BED PheRS in two independent biobanks: BioVU and All of US representing a weighted sum of each participant’s ED phenome burden. Each PheRS is highly predictive of ED case control status across biobanks, highlighting its portability and its utility in identifying controls with high ED phenome burden (high PheRS controls) that lack a formal clinical diagnosis within their EHR as “likely” cases. We can also use PheRS as a quantitative phenotype in genetic association analyses in increase statistical power and expand genetic associations with each ED. By conducting transcriptome-wide association studies of each PheRS and binary case control status of each ED, we identified genes that have not been previously associated with EDs, but have been associated with neuropsychiatric, metabolic, and anthropometric traits. Taken together, our results demonstrate the utility of integrating clinical phenome profiles into genetic association studies to promote gene discovery.

## Methods

### The Synthetic Derivative and BioVU

The Vanderbilt University Medical Center (VUMC) EHR houses a deidentified research data warehouse called the synthetic derivative (SD) containing over 3.5 million individuals and capturing over 30 years of longitudinal data. Records have been stripped of any identifying information in compliance with the Health Insurance Portability and Accountability Act (HIPAA) and dates have been shifted by a random constant to preserve temporality.^32,33^ A subset of samples within the SD are housed within BioVU, VUMC’s EHR-linked biobank contains over 330,000 DNA samples that have been genotyped on the Illumina MEGA^Ex^ array. The continued use of BioVU and the SD have been approved by the Vanderbilt University Medical Center Institutional Review Board (IRB).

### All of Us

The All of Us research program at the National Institutes of Health (NIH) researcher workbench was used to access EHR and genetic data (CDR v8).^34^ Because the data within All of Us has been stripped of any identifying information, it is considered non-human subjects research.

Phenotype data used in this analysis was pulled from CDR v8. The ICD codes from the 280k individuals with genetic data and EHRs were mapped to phecodeX using PheTK and used as a test set to deploy PheRS.^35^

### Phenome-wide association study of eating disorders in the SD (VUMC)

To conduct a PheWAS of AN, BN, and BED, we first mapped ICD-9 and ICD-10 to the latest version of phecodes (phecodeX) using the PheWAS R package.^36,37^ To be considered a case for any phecode, we required at least 2 instances of a code on 2 distinct dates. We identified participants with the AN (MB_293.1) BN (MB_293.2) and BED (MB_293.3) phecodes.

Controls were selected among participants with no history of any eating disorder phecode (**Table S1)** in their medical record and matched to cases using 1:10 propensity score matching on unbalanced EHR-reported race categories. We restricted phenotypic analyses to a high use medical population: having at least 5 distinct visits within a 3-year timeframe and excluded any participants that had genetic data in BioVU. Demographics by case control status for AN, BN, and BED within this SD subset are reported in **Table1**.

To establish comorbidity profiles for AN, BN, and BED within we conducted a PheWAS of each ED. We fit a logistic regression model with ED status (AN, BN, or BED) as the main predictor and phecodes as the outcome adjusting for age, sex, EHR-reported race, EHR-reported ethnicity, and the number of visits on distinct days using the PheWAS R package.^26,37^ We required each phecode outcome to have at least 50 cases to be included in in our analyses. To determine statistical significance, we used a Bonferroni p-value threshold (p < 0.05/ the number of total phecodes tested) to account for multiple testing. The number of codes tested, and the p value thresholds used are available in the **supplementary tables**.

### Cross biobank phenotype risk score construction and application

We used effect estimates (beta) from the significant phenotypes our AN, BN, and BED PheWASs to construct PheRS for each ED in two EHR-linked biobanks, BioVU and All of Us. To calculate PheRS, we multiplied the weights by an indicator variable for whether or not each diagnosis was present within a participant’s medical record and calculated a sum for each participant for each disorder.^24,26,38^ Each PheRS represents a weighted sum of an individual’s respective ED associated phenotypic burden. In BioVU, we used 70,439 individuals of European genetic ancestry as our test set and in All of Us, we leveraged the 280k individuals with EHR and genetics data (CDR v8).

To test predictive performance of each PheRS to the specified ED, we tested whether ED status was associated with each PheRS with covariates (Full Model) and without covariates (Base Model) and calculated the receiver operator characteristic (ROC) curve area under the curve (AUC) with 95% confidence intervals using the pROC R package.^39^ In BioVU and All of Us, we adjusted for age, sex, the first ten principal components of genetic ancestry, and the number of visits as covariates in the full models.

### Transcriptome-wide association studies of binary and quantitative phenotypes of Eds

Using the individual level genotype data in BioVU, we leveraged machine learning models such as PrediXcan, UTMOST, and JTI to generate SNP weights using GTEx as a reference panel and calculate genetically predicted gene expression (GREx) for the 70,439 individuals of European ancestry in BioVU.^40–43^ We required prediction models to have a minimum prediction performance R^2^ > 0.1, and selected the best preforming gene/tissue pair from the best performing prediction model.^26,44^ GREx was scaled to a mean of 0 and a standard deviation of 1 to use in association analyses. To test the association between each ED binary phenotype we fit a logistic regression model with ED case control status as the outcome, GREx as the main predictor and adjusted for age, sex, the first 10 principal components of genetic ancestry, and number of visits as covariates. To test the association between the quantitative phenotype from PheRS with GREx, we fit a linear regression model with each ED PheRS as the outcome, GREx as the main predictor and adjusting for the same set of covariates as previously described.

## Results

### PheWAS of AN and BN capture highly correlated neuropsychiatric and metabolic phenotypes

For our PheWAS of AN, we found a significant number of neuropsychiatric traits associated with AN status including Anxiety and anxiety disorders (β = 2.86, OR = 17.47, p = 9.12e-204), Obsessive-compulsive disorder (β = 3.58, OR = 35.90, p = 3.76e-48), Mood [affective] disorders (β = 2.83, OR = 16.96, p = 1.46e-203), major depressive disorder (MDD) (β = 2.77, OR = 16.03, p = 3.87e-176), and several phecodes reflecting suicidal ideation (Suicide ideation and attempt or self-harm (β = 2.23, OR = 9.30, p = 1.26e-59), Suicidal ideations (β = 2.32, OR = 10.14, p = 2.65e-51), Suicide and self-inflicted harm (β = 2.27, OR = 9.70, p = 5.45e-32)). (**Figure 1A**). In addition to these strong neuropsychiatric associations, we also found significant associations with metabolic phenotypes including abnormal weight loss and underweight (β = 5.23, OR = 187.16, p = 2.75e-271), malnutrition and underweight (β = 5.01, OR = 150.30, p = 0.00e-00), abnormal weight loss (β = 4.96, OR = 143.49, p = 1.74e-262), protein calorie malnutrition (β = 4.36, OR = 78.02, p = 7.06e-147), underweight (β = 4.47, OR = 87.13, p = 5.31e-25), and failure to thrive (β = 2.20, OR = 9.01, p = 7.65e-15) (**Figure 1A)**. Additionally, we observed protective effects (negative effect estimates) among obesity related phenotypes such as obesity and overweight (β = −1.72, OR = 0.23, p = 5.70e-14), obesity (β = −1.88, OR = 0.15, p = 1.94e-13), and morbid obesity (β = −2.83, OR = 0.06, p = 1.21e-6) (). In addition to these key clinical features of AN, this PheWAS also captures some of the key AN symptomatology such as bradycardia (β = 3.55, OR = 34.94, p = 1.70e-66), hypotension (β = 2.67, OR = 14.46, p = 3.86e-52), dizziness and giddiness (β = 1.75, OR = 5.76, p = 5.40e-33), and syncope and collapse (β = 2.00, OR = 7.39, p = 4.20e-43) (**Figure 1A)**.

**Figure 1:**
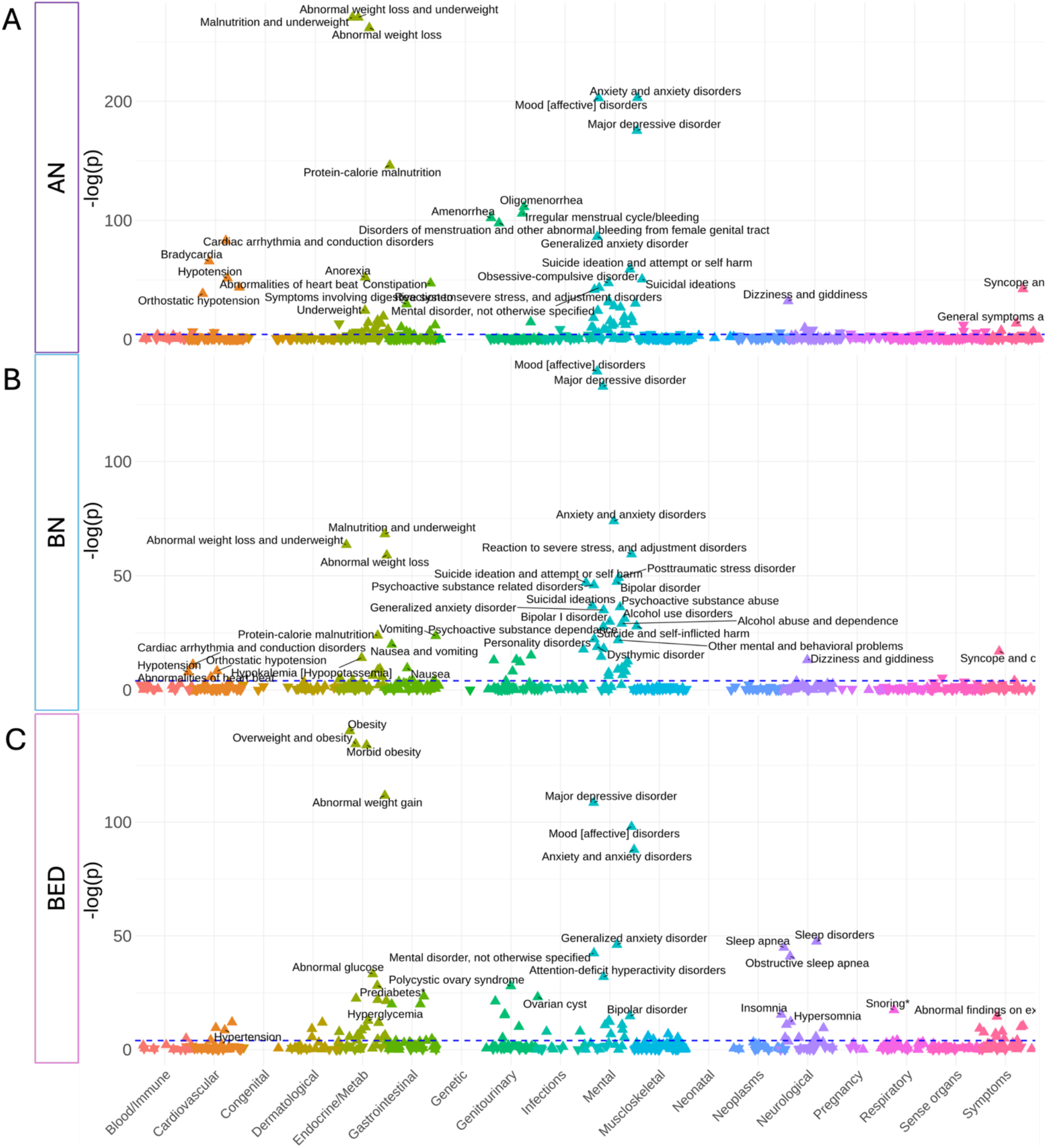
PheWAS of AN, BN, and BED capture clinically relevant phenome that is unique and shared across these EDs. **A)** PheWAS of AN. **B)** PheWAS of BN. **C)** PheWAS of BED. The triangles indicate the direction of effect (+beta = upward pointing triangle), and the Bonferroni significance threshold is indicated by the blue dotted line (p< Bonferroni p-value thresholds defined in **Supplementary Tables**).

For BN, we observed similar trends with significant associations among neuropsychiatric traits (mood [affective] disorders (β = 3.69, OR = 40.36, p = 3.10e-140), MDD (β = 3.33, OR = 28.02, p = 1.50e-133), anxiety and anxiety disorders (β = 2.32, OR = 10.14, p = 1.13e-74), posttraumatic stress disorder (β = 2.96, OR = 19.27, p = 7.84e-50), and suicidal ideations (β = 2.70, OR = 14.81, p = 1.30e-37)) and metabolic traits (malnutrition and underweight (β = 2.78, OR = 16.06, p = 5.47e-69), abnormal weight loss (β = 3.16, OR = 23.58, p = 1.03e-59), abnormal weight loss and underweight (β = 3.25, OR = 25.69, p = 2.63e-64), and protein calorie malnutrition (β = 2.66, OR = 14.30, p = 1.32e-24) (**Figure 1B)**. Additionally, purging related phenotypes such as nausea (β = 1.04, OR = 2.82, p = 2.56e-10), vomiting (β = 1.45, OR = 4.28, p = 1.22e-20), and nausea and vomiting (β = 1.26, OR = 3.52, p = 1.22e-20) were also significantly associated with BN.

### Phenotypic associations with BED identify neuropsychiatric and weight gain and glucose metabolism, and other obesity-related phenotypes

For our PheWAS of BED, we identified phenotypes associated with neuropsychiatric traits, such as MDD (β = 2.98, OR = 19.77, p = 2.80e-109), mood [affective] disorder (β = 2.89, OR = 17.92, p = 1.09e-98), anxiety and anxiety disorders(β = 2.66, OR = 14.29, p = 1.33e-88), attention-deficit hyperactivity disorders (ADHD) (β = 2.37, OR = 10.63, p = 9.63e-33), and bipolar disorder (β = 1.78, OR = 5.93, p = 1.83e-15) (**Figure 1C).** Additionally, our BED PheWAS identified weight gain and obesity phenotypes such as obesity (β = 3.69, OR = 40.41, p = 8.50e-141), overweight and obesity (β = 3.66, OR = 38.70, p = 4.56e-135), morbid obesity (β = 3.72, OR = 41.35, p = 1.55e-134), abnormal weight gain (β = 4.39, OR =80.39, p = 2.28e-122) and metabolic phenotypes such as abnormal glucose (β = 1.74, OR = 5.64, p = 6.06e-34), hyperglycemia (β = 1.45, OR = 4.27, p = 1.77e-13), and prediabetes (β = 2.87, OR = 17.70, p = 7.16e-29). Additionally we observed phenotypes that have strong associations with obesity such as hypertension (β = 0.86, OR = 2.36, p = 2.74e-9) and sleep disorders such as sleep apnea (β = 2.00, OR = 7.44, p = 1.30e-45), obstructive sleep apnea (β = 2.07, OR = 7.92, p = 9.26e-42), insomnia (β = 1.54, OR = 4.69, p = 3.67e-16), hypersomnia (β = 2.10, OR = 8.16, p = 5.82e-13), sleep disorders (β = 1.89, OR = 6.60, p = 2.80e-48), and snoring (β = 2.24, OR = 9.35, p = 3.67e-18).

### Despite a significant amount of shared phenotypic features among AN, BN, and BED, differences in effect size distinguish each ED

In total there were 98 phenotypes associated with AN, 59 associated with BN, and 84 associated with BED. Of these 32 were unique AN associations, 5 were unique to BN, and 53 were unique to BED. There are 13 phenotypes shared among AN and BED, 36 between AN and BN, 1 between BN and BED, and 17 were shared across all three EDs. Of those that are shared with AN and BED, we see that obesity related phenotypes have a positive effect size for BED and are negatively associated with AN and that underweight phenotypes are positively associated with AN and BN (**Figure 2**). Additionally one of the key diagnostic criteria for BN is a cycle of binge eating followed by compensatory behavior to avoid weight gain; one common compensatory behavior associated with BN is vomiting. Individuals with the binge/purge subtype of AN are more likely to experience diagnostic crossover to BN over time. We observe that both AN and BN are associated with several vomiting phenotypes; however, the effect size for those phenotypes in BN is larger; aligning with key BN symptomatology (**Figure 2)**.

**Figure 2:**
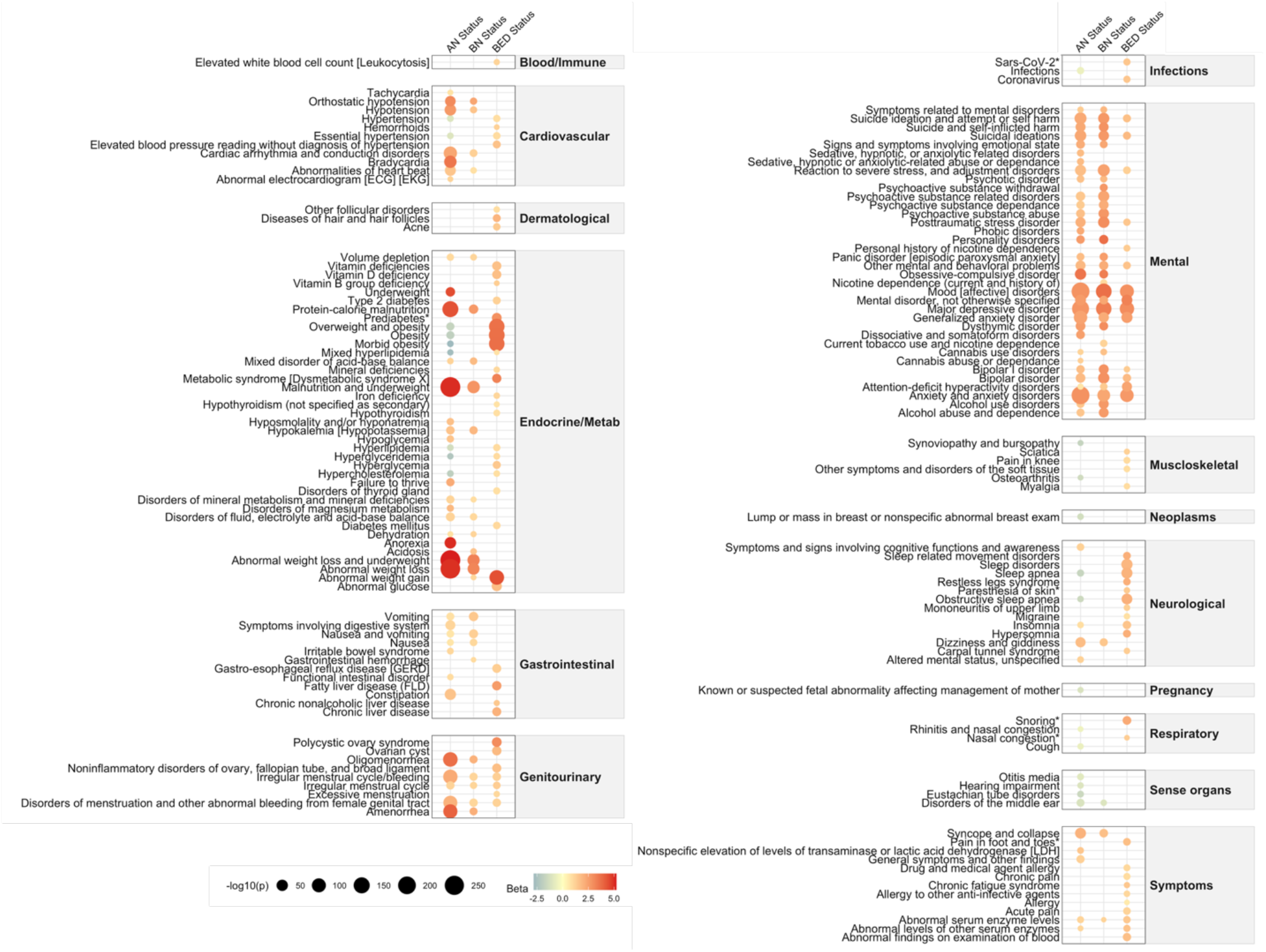
Comparison of shared and distinct phenome across AN, BN and BED. This bubble plot shows all statistically significant phenome associated with each ED. The color of the bubble corresponds to the effect size (beta) with red being positive and blue being negative and the size is magnitude of the - log10(p-value).

### PheRS are highly predictive of their corresponding ED in BioVU and All of Us

Using the effect estimates (β) from our AN, BN, and BED PheWAS as weights (*w*), we constructed PheRS for each ED using their respective PheWAS. We deployed these weights in two additional independent populations – 1) genotyped BioVU participants of European ancestry, and 2) 280k All of Us participants with genetic and EHR data (**Figure 3**). Using the AN PheWAS to construct an AN PheRS, we found that AN cases had a significantly higher mean PheRS compared to controls with no ED history (μ_cases_ = 38.31 (20.10), (μ_controls_ = 2.56 (9.37), p = 7.79e-75; Wilcoxon Rank Sum test) (**Figure 4A**). We tested whether the AN PheRS was predictive of AN case control status by fitting a logistic regression model adjusting for age, sex, the first ten principal components of genetic ancestry, and number of visits as covariates (Full Model) and a model with just the PheRS as a predictor (Base Model). We found that the AN PheRS was highly predictive of AN case control status in both the full model (p = 3.23e-115, AUC = 0.968 (0.95-0.98)) and the base model (p = 1.27e-156, AUC = 0.95 (0.93-0.97)) in BioVU **(Figure 3A**). We applied this framework to our BN, and BED PheRS. We found that the BN PheRS was significantly higher in BN cases (μ_cases_ = 27.57 (19.50), μ_controls_ = 5.69 (8.44), p = 4.77e-38; Wilcoxon Rank Sum test) (**Figure 4B**) and that it was highly predictive of BN status in BioVU in the Full Model (p = 1.03e-57, AUC = 0.95 (0.93-0.97)) and in the Base Model (p = 3.47e-81, AUC = 0.88 (0.85-0.92) (**Figure 3B**). For the BED PheRS we found that it was significantly higher in BED cases compared to controls (μ_cases_ = 43.67 (20.94), μ_controls_ = 9.26 (11.16), p = 8.47-16; Wilcoxon Rank Sum test) (**Figure 4C**) and highly predictive of BED status in BioVU in both the Full (p = 4.49e-28, AUC = 0.97 (0.95-0.99)) and Base Models (p = 7.27e-34, AUC = 0.93 (0.87-0.99)) (**Figure 3C**).

**Figure 3:**
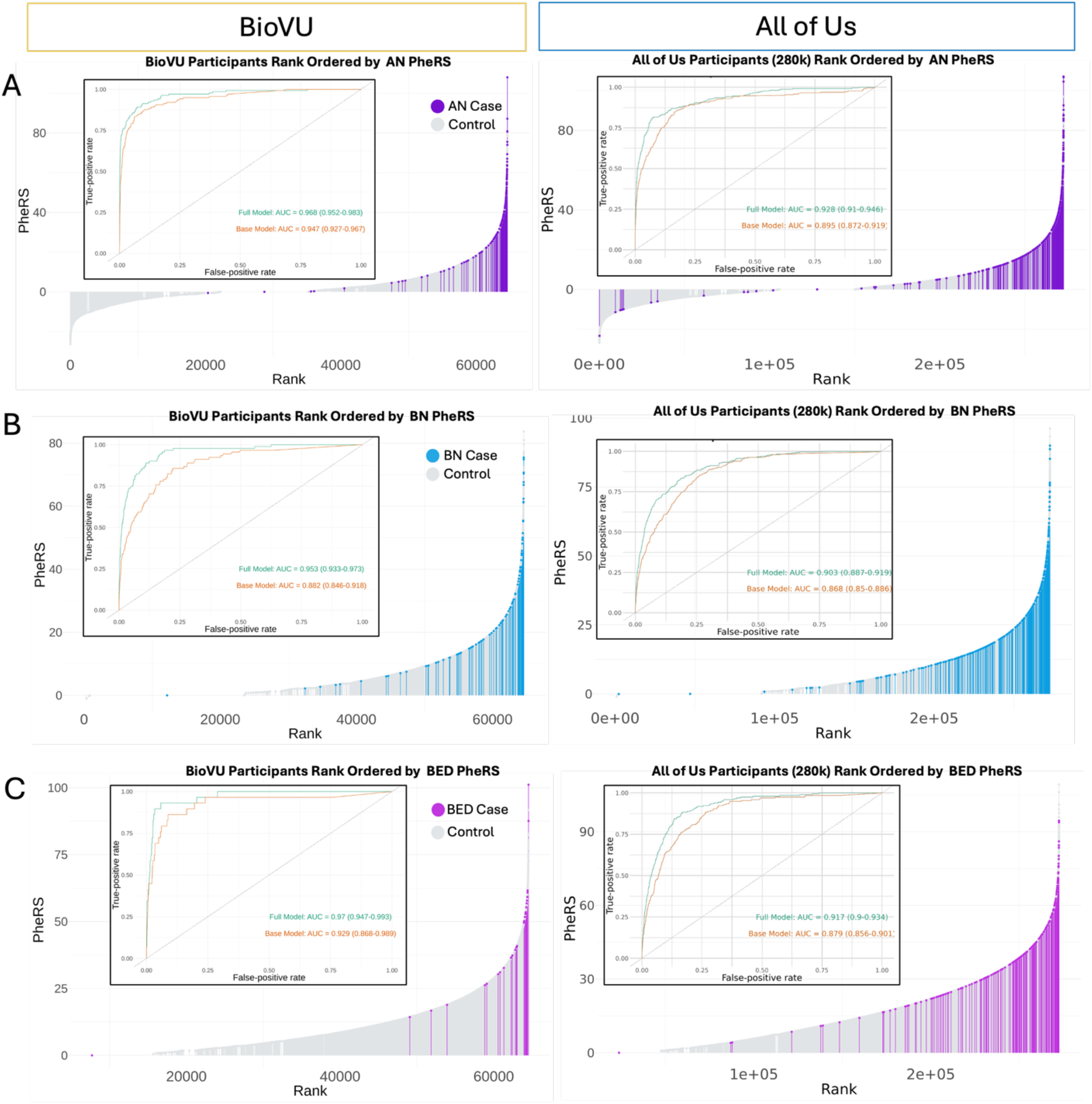
Construction and application of ED PheRS demonstrates high predictability and portability of PheRS across biobanks. **A)** Comparison of AN PheRS in BioVU and All of Us. Rank ordered distribution plots with cases (purple) and controls (grey). **B)** Comparison of BN PheRS in BioVU and All of Us. Rank ordered distribution plots with cases (blue) and controls (grey). **C)** Comparison of BED PheRS in BioVU and All of Us. Rank ordered distribution plots with cases (pink) and controls (grey).

**Figure 4:**
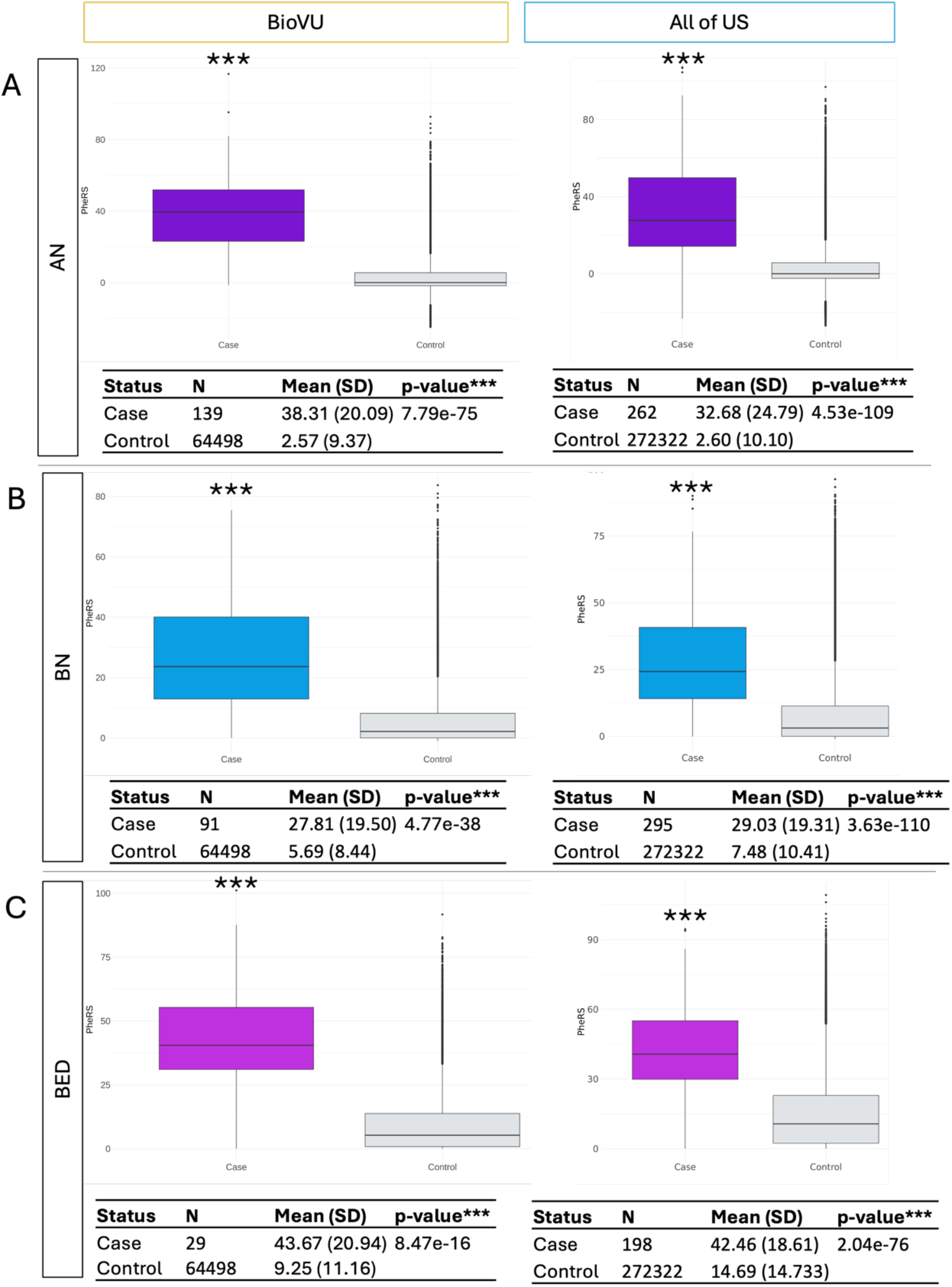
ED cases have higher mean PheRS compared to controls across biobanks. **A)** Mean PheRS comparison between AN cases and controls with no history of EDs in BioVU and All of Us. **B)** Mean PheRS comparison between BN cases and controls with no history of EDs in BioVU and All of Us. **C)** Mean PheRS comparison between BED cases and controls with no history of EDs in BioVU and All of Us. Statistical comparison of means was done using a Wilcoxon Rank sum test to calculate the p-values.

We deployed this same framework in our All of Us population and found a very similar trend: ED cases had significantly higher mean PheRS compared to controls with no history of an ED within their records: AN (μ_cases_ = 32.68 (24.79), μ_controls_ = 2.60 (24.78), p =4.53e-109; Wilcoxon Rank Sum test); BN: μ_cases_ = 29.03 (7.48), μ_controls_ = 7.48 (19.31), p = 3.63e-110; Wilcoxon Rank Sum test); BED: μ_cases_ = 42.46 (18.61), μ_controls_ = 14.69 (14.73), p = 2.04e-76; Wilcoxon Rank Sum test) (**Figure 4B**). We found that each ED PheRS was also highly predictive of ED case control status: the AN PheRS: Full Model (p = 2.76e-177, AUC = 0.92 (0.91-0.94)) and Base Model (p = 4.27e-282, AUC = 0.90 (0.87-0.92)); BN PheRS: Full Model (p = 8.19e-148, AUC = 0.90 (0.87-0.92)) and Base Model (p = 6.98e-193, AUC = 0.87 (0.85-0.89)); BED PheRS: Full Model (p = 9.53e-101, AUC = 0.92 (0.90-0.93)) and Base Model: (p = 4.27e-282, AUC = 0.88 (0.86-0.90)) (**Figure 4B-D**). These results highlight the high level of portability of PheRS, across two independent biobanks.

### Phenotypic sharing across EDs does not drive cross disorder prediction models

To test whether each PheRS is predictive across EDs we fit several logistic regression models. For example, to test whether the phenotypic features captured in the AN PheRS would also accurately predict BN status given there is significant phenotypic overlap. Because there is diagnostic crossover between AN and BN as well as some of the other EDs, participants who had two ED diagnoses were excluded from these analyses. We found that the AN PheRS was unable to accurately predict BN status when adjusting for age, sex, the first ten principal components of genetic ancestry and number of visits in both BioVU (*β*= −2.81 p=1.0) and All of Us (*β*= 1.03e-15 p=1.0). We observed similar patters across ED PheRS: AN PheRS is not predictive of BED status in BioVU (*β*= 3.91e-17 p=1.0) or All of Us (*β*= 1.03e-15 p=1.0), the BN PheRS is not predictive of AN Status in BioVU (*β*= −3.61e-15 p=1.0) and in All of US (*β*= −1.99e-16 p=1.0) or BED Status in BioVU (*β*= −3.6e-15, p=1.0) and All of US (*β*= −2.0e-16 p=1.0), and the BED PheRS is not predictive of AN status in BioVU (*β*= 3.91e-17 p=1.0) and All of Us (*β*= 3.16e-17p=1.0) or BN Status in BioVU (*β*= 3.91e-17 p=1.0) and All of Us (*β*= 3.16e-17, p=1.0). These results highlight that the ED PheRS can accurately predict the ED for which they were designed.

### TWAS of AN, BN, and BED case control status and each ED PheRS identify genes not previously implicated with EDs, but have been associated with neuropsychiatric, metabolic and anthropometric traits

To test whether GREx was associated with ED case control status and their corresponding PheRS, we conducted a TWAS testing each ED outcome with GREx adjusting for age, sex, the first ten principal components of genetic ancestry, and number of visits (**Figure 5**). The TWAS of AN case control status identified 5 genes that were significantly associated after applying a tissue-based Bonferroni correction: *NRDE2* (β = 0.0008, p = 6.41e-7), *EDAR* (β = 0.0002, p = 3.61e-5), *LINC01960* (β = 0.0007, p = 3.18e-5), *AC025627.1* (β = - 0.0007, p = 5.01e-5), and *AC098829.1* (β = −0.0006, p = 3.09e-4) (**Figure 5, bottom)**. TWAS of the AN PheRS identified 4 genes that passed our tissue specific Bonferroni correction that have been previously associated with neuropsychiatric and metabolic traits but has no previous ED associations. *ABCB8* (β = 0.15, p = 4.39e-7)*, GOLGA1*(β = −0.13, p = 1.18e-4)*, ELAVL2* (β = - 0.13, p = 1.93e-4), and *PLA2G1B* (β = 0.13, p = 2.51e-4) (**Figure 5, top)**. TWAS of BN case control status identified 2 genes that passed our tissue-based Bonferroni correction: *MN1* (β = 0.0007, p = 1.14e-5) and *ZBED3* (β = 0.0006, p = 3.0e-4) (**Figure 5, bottom**). The BN PheRS TWAS identified 3 genes that passed our Bonferroni correction: *NDUFAF3* (β = −0.12, p = 4.13e-5), *PRPF4B* (β = −0.12, p = 7.10e-5), and *AC137630.3* (β = 0.10, p = 7.16e-5) (**Figure 5, top**). TWAS of BED identified 3 genes: *ANAPC16* (β = −0.0003, p = 2.06e-5)*, PITX2* (β = 0.0003, p = 2.93-5), and *GRIN2A* (β = −0.0003, p = 4.12e-5) (**Figure 5, bottom**). TWAS of the BED PheRS identified 3 genes: *FOXL1*(β = −0.16, p = 2.53e-6), *DOCK1* (β = −0.15, p = 1.56e-5), and *BNIP2* (β = 0.14, p = 43.04-5) (**Figure 5, top**).

**Figure 5:**
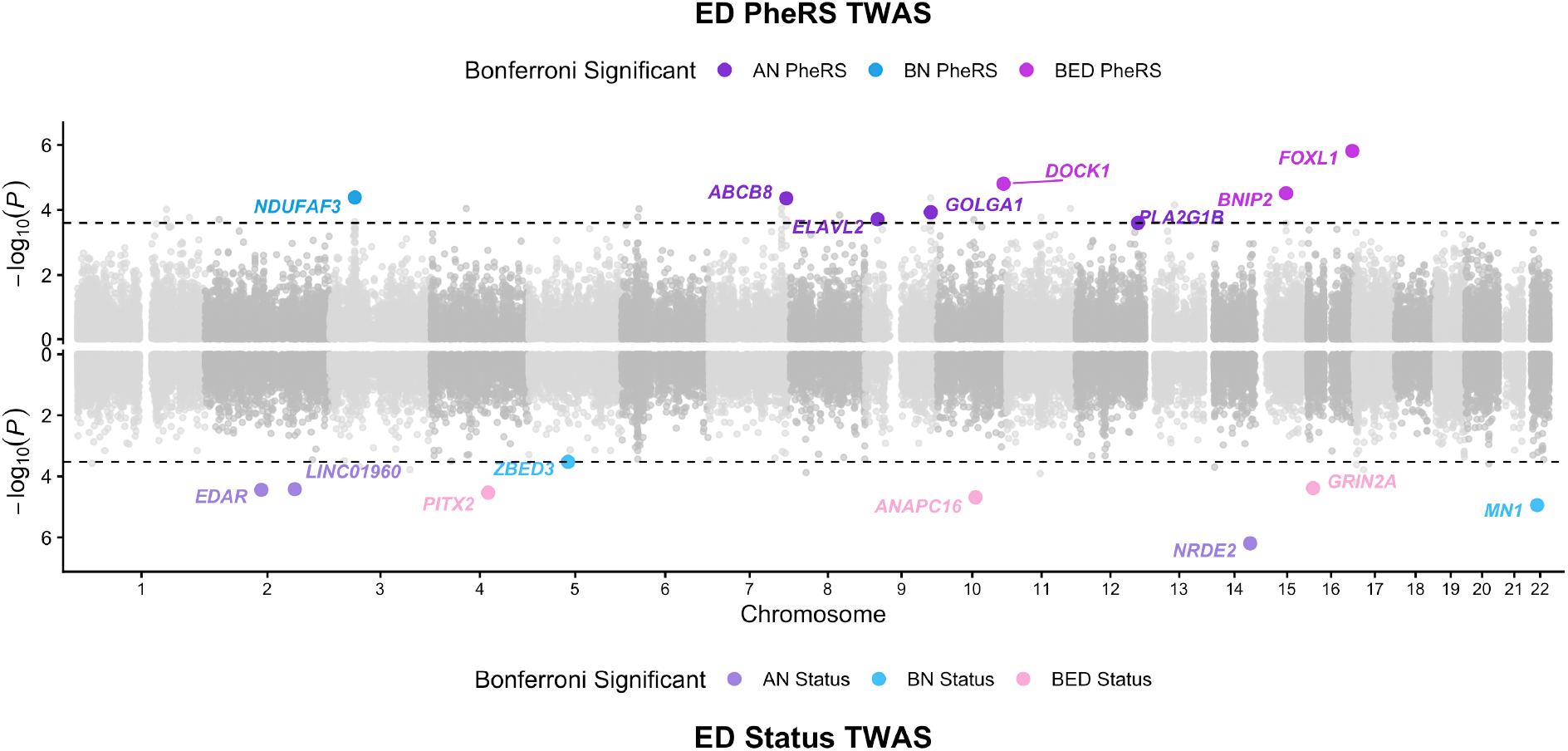
Transcriptome-wide association studies of AN, BN, and BED PheRS identify novel genes associated with neuropsychiatric, meta^1^bolic, and anthropometric traits. Miami plot of ED PheRS TWAS associations (top) and ED binary case control status (bottom). Statistical significance was determined using a Bonferroni correction using 0.05 divided by the number of genes tested per tissue.

## Discussion

Our study leverages EHR-derived phenome profiles of AN, BN, and BED to characterize differential and shared phenotypic patterns across EDs and use these phenome profiles to conduct better powered genetic analyses of EDs through cross-biobank construction and application of PheRS for AN, BN, and BED. These PheRS are highly predictive of ED case control status and have the potential for to identify “likely” ED cases, potentially aiding in increasing GWAS sample sizes.^25^ Sample sizes of ED GWAS have grown substantially over the past decade, with one of the earliest AN GWAS consisting of a total sample size of ∼4700 participants in 2010.^45^ Large consortium based efforts through the Psychiatric Genomics Consortium and the Eating Disorders Genetics Initiative (EDGI) have spearheaded efforts to collect genetic samples from individuals with EDs, harmonize genomic analyzes, and share summary statistics. These efforts have resulted in sample sizes continuously growing and reaching over 24,000 AN cases, over 39,000 binge-eating behavior cases, and over 1.2 million controls.^11,12,46^ Recruitment of ED cases into genetic studies remains a challenge due to under-disclosure and underdiagnosis in clinical settings. Continued efforts to increase sample sizes and increase statistical power are essential for understanding the underlying genetic mechanisms of EDs.

Our PheWAS was able to capture key diagnoses that often occur with each ED as well as other key symptomatology. For example, rates of cardiovascular anomalies such as bradycardia occur at a high rate with individuals with AN.^47–49^ Bradycardia was significantly associated in our AN PheWAS. BN has also been associated increased risk of cardiovascular events.^50^ We also observed associations with BN and hypotension, abnormal heartbeats, and cardiac arrythmias in our PheWAS (**Figure2**). Both AN and BN were associated with hypotension and BED was association with hypertension (**Figure2**). These results are consistent with differential patterns in blood pressure levels across eating disorders centered on calorie depravation resulting in extreme drops in blood pressure in comparison hypertension in BED that is likely mediated the strong correlation with obesity and other metabolic disorders.^51^

In addition to these cardiovascular complications, we also observed a strong enrichment of neuropsychiatric traits across AN, BN and BED. The co-occurrence with and shared genetic drivers of EDs and other neuropsychiatric traits is well established. Anxiety, bipolar, major depressive disorder, mood affective disorder, post-traumatic stress disorder (PTSD), and suicidal ideations are associated with AN, BN, and BED, whereas traits such as obsessive-compulsive disorder (OCD) were associated with AN and BN, not BED in our analyses. This aligns observational studies that rates of OCD are higher among individuals with AN and BN in comparison to BED.^52^

Metabolic dysfunction also plays critical role in ED pathogenesis. GWAS of an have played a critical role in establishing AN as a neurometabolic disorder.^11^ Binge-eating behavior also has strong genetic correlations with metabolic phenotypes with opposite direction of effect from AN.^11,12^ We observe similar trends in out PheWAS results with BED having significant associations with hypercholesterolemia, hyperglyceridemia, hyperlipidemia and AN having significant associations for these metabolic traits, but in the opposite direction (**Figure 2**).

Associations such as metabolic syndrome, prediabetes, diabetes mellitus, type 2 diabetes were only associated with BED. **(Figure2**). Additionally, we also observe distinct patterns of weight loss and weight gain phenotypes with AN and BN being associated with abnormal weight loss, underweight, and BED associations with obesity and abnormal weight gain (**Figure 2**).

The construction and application of PheRS for Mendelian and complex traits have demonstrated that PheRS are a useful tool for understanding complex phenotypic patterns within the EHR. PheRS were first used to capture the constellation of phenotypes that often clinically present with rare, Mendelian disorders. PheRS were successfully able to identify patients with undiagnosed Mendelian disease within the EHR.^24,38^ This approach has been expanded to several complex traits including several neuropsychiatric traits such as tic disorders MDD, anxiety, and PTSD and well as pancreatic cancer, and lupus.^25,28–30,53^ In addition to being a tool to understand phenotypic complexity, PheRS can also be used to enhance genetic association studies. Aggregate PheRS across multiple related eye diseases was able to provide biological context and provide mechanistic insight to the their shared genetic architecture and identify mechanisms driving Mendelian disease phenome, demonstrating that PheRS can be used as a quantitative phenotype in genetic association analyses.^26,27^

Our TWAS of both case control status and PheRS for AN, BN, and BED yielded different gene sets; highlighting these as two complementary approaches to identify novel genes associated with EDs. The genes identified in both sets of analyses have previously been implicated in other neuropsychiatric, metabolic, and anthropometric traits. Genes associated with AN case control status identified genes with wither no previous ED association or genes associated with metabolic or anthropometric traits. *NRDE2* is a gene that is involved in RNA splicing and the cellular response to DNA damage.^54^ In GWAS, *NRDE2* has been associated with metabolic markers such as gut microbiota, free cholesterol measurements, and serum creatinine levels, anthropometric traits such as body height, hormone measures such as bioavailable testosterone measurements, as well as reduced lifespan in females.^55–60^ *EDAR* encodes ectodysplasin A receptor which plays a key role in the development of hair, skin, teeth, and sweat glands as well as BMI-adjusted weight circumference measures.^61–63^ *AC098829.1* and *AC025627.1* are two lncRNAs that have not been previously associated with specific phenotypes. TWAS of AN PheRS identified genes associated with metabolic and neuropsychiatric traits. *ABCB8* is a gene that encodes an ATP binding protein that previously been associated with serum metabolite levels, opioid dependence, diastolic blood pressure, and amino acid measurements.^64–67^ *GOLGA1* encodes a Golgi-based protein involved in vesicular trafficking.^68^ GWAS have associated variation in *GOLGA1* with fasting insulin, substance use disorder, metabolite measures, and trafficking (rab9 effector) protein levels.^69–71^ *ELAVL2* encodes a RNA binding protein that has previously been associated with multiple neuropsychiatric traits and brain including neuroticism, major depressive disorder (MDD), insomnia, metabolite measurements in elite athletes, anxiety, schizophrenia, smoking initiation, and cortical morphology.^64,72–77^

BN TWAS identified genes associated with anthropometric and metabolic traits. *MN1* is a proto-oncogene that has been associated with lung expiratory volume measurements, COPD, mean hemoglobin measures, erythrocyte volume, platelet count, anthropometric traits such as hip-waist ratio, and heart rate.^78–81^ *ZBED3* is associated with several metabolic traits including type 2 diabetes and fasting glucose levels, and hbA1c levels, anthropometric traits such as BMI and childhood BMI, and self-harm behavior.^82–86^ BN PheRS TWAS identified genes associated with brain shape and metabolism. *NDUFAF3* encodes a mitochondrial complex that is associated a rare inborn error of metabolism with severe neurological symptoms.^87^ BN PheRS is associated with *PRPF4B* is associated with brain shape measures.^88^ *AC137630.3* is a lncRNA that has not been previously associated with EDs. To date, there are no BN GWAS. Implementing this PheRS based TWAS approach has the potential to serve as hypothesis generating analyses for BN genetics.

TWAS of BED identified three genes that passed the Bonferroni significance threshold. *ANAPC16* encodes a cell cycle regulator that has genetic variants that have been associated with body height, gut microbiota, and type 2 diabetes. ^57,89–91^ *PITX2* encodes a transcription factor in which variation has been associated with atrial fibrillation and heart failure.^92,93^ *GRIN2A* encodes a subunit of the glutamate receptor. Genetic variants in *GRIN2A* have been associated with neuropsychiatric disorders such as schizophrenia, ADHD, bipolar disorder, autism spectrum disorder and MDD ^94,95^ BED PheRS TWAS identified three genes that were associated with brain measurements, cardiovascular disease, anthropometric traits and BMI. *FOXL1*encodes a transcription factor with genetic variants previously associated to cerebral cortex surface area and thickness, body height, body adipose distribution and coronary atherosclerosis.^96–99^ *DOCK1* has been associated with anthropometric traits such as bodyweight, adipose amount, and metabolic traits such as insulin resistance, lipoprotein measurements, cholesterol levels, and metabolic syndrome.^100–105^

PheRS are a valuable tool to understand complex phenotypes such as AN, BN, and BED and expand genetic associations with EDs. The implementation of this cross-biobank approach highlights the portability of PheRS, ease of implementation, and ability to identify biologically relevant novel genetic associations.

## Data and code availability

Information on how to collaborate and the BioVU data sharing policy can be found at: https://victr.vumc.org/how-to-use-biovu/ All work conducted in BioVU was approved by the institutional review board (IRB # 15187) This study used data from the *All of Us* Research Program’s [Registered/Controlled] Tier Dataset (version 8), available to authorized users on the All of Us Researcher Workbench version 2.0.

## Data Availability

All data produced in the present study are available upon reasonable request to the authors

## Acknowledgements

We gratefully acknowledge *All of Us* participants for their contributions, without whom this research would not have been possible. We also thank the National Institutes of Health’s *All of Us* [Research Program](https://allofus.nih.gov/) for making available the participant data [and/or samples and/or cohort] examined in this study.

